# Effectiveness of adjuvanted RSVPreF3 vaccine against cardiorespiratory complications and mortality across two seasons among older adults with COPD

**DOI:** 10.64898/2026.12.15.26369945

**Authors:** Fonseca Maria João, Bratković Stanislava, Çolak Yunus, Helleberg Marie, Vestbo Jørgen, Burns Sara, Spanggaard Maria, Løwe Lundgren Kasper, Gkalapi Foteini, Theiss-Nyland Katherine

**Affiliations:** GSK, Lisbon, Portugal; GSK, Copenhagen, Denmark; Department of Respiratory Medicine and the Copenhagen General Population Study, Copenhagen University Hospital – Herlev and Gentofte, Copenhagen, Denmark; Department of Infectious Diseases and Center of Excellence for Health, Immunity and Infections, Rigshospitalet – Copenhagen University Hospital, Copenhagen, Denmark; University of Manchester, Manchester, United Kingdom; GSK, Boston, United States; EY Parthenon, Copenhagen, Denmark; GSK, Athens, Greece; GSK, London, United Kingdom

**Keywords:** Adjuvanted RSVPreF3 vaccine, COPD, Exacerbations, Mortality, Vaccine Effectiveness, MACE

## Abstract

**Purpose:** Older adults with chronic obstructive pulmonary disease (COPD) are at increased risk of severe adverse outcomes following respiratory syncytial virus (RSV) infection. While the adjuvanted RSVPreF3 vaccine shows high effectiveness (VE) against RSV-specific endpoints, evidence on downstream adverse outcomes in adults with COPD is limited. We evaluated VE against severe cardiovascular and respiratory outcomes, and mortality across two consecutive RSV seasons in patients with COPD.

**Methods:** This nationwide Danish cohort study included individuals aged ≥60 years with COPD from Aug 5, 2024, to May 31, 2026. Adjuvanted RSVPreF3-vaccinated individuals were matched 1:4 to unvaccinated individuals using risk-set sampling with exact and propensity score nearest-neighbor matching. Date of vaccination was the index date, matched unvaccinated individuals were assigned the same index date as their matched counterparts. Follow-up started 14 days after index date and continued until outcome occurrence, death, migration, another RSV vaccination, or end of study period. Time-to-event analyses used Cox proportional hazards models with VE estimated as (1 − hazard ratio) × 100. When <5 events occurred, VE was estimated as (1 − incidence rate ratio) × 100. When 1–4 events occurred, a range was provided for VE estimates.

**Results:** The one-season analysis included 11,552 vaccinated and 46,207 matched unvaccinated individuals; the two-season analysis included 7,447 vaccinated and 29,788 matched unvaccinated individuals. Two-season VE against RSV-related severe exacerbations was 69.1% (95% confidence interval: 32.3; 85.9), VE against all-cause major adverse cardiovascular events was 17.7% (4.1; 29.4), and VE against cardiovascular mortality was 29.0% (14.7; 40.9). Corresponding one-season VE estimates were 77.1–94.3% (47.5–72.8; 92.2–99.7), 15.6% (-2.3; 30.4), and 31.2% (11.3; 46.6), respectively.

**Conclusions:** In older adults with COPD, adjuvanted RSVPreF3 vaccination benefits extend beyond prevention of acute RSV disease and include protection against downstream cardiovascular and respiratory outcomes, a protection sustained across two RSV seasons.

**Graphical Abstract:** 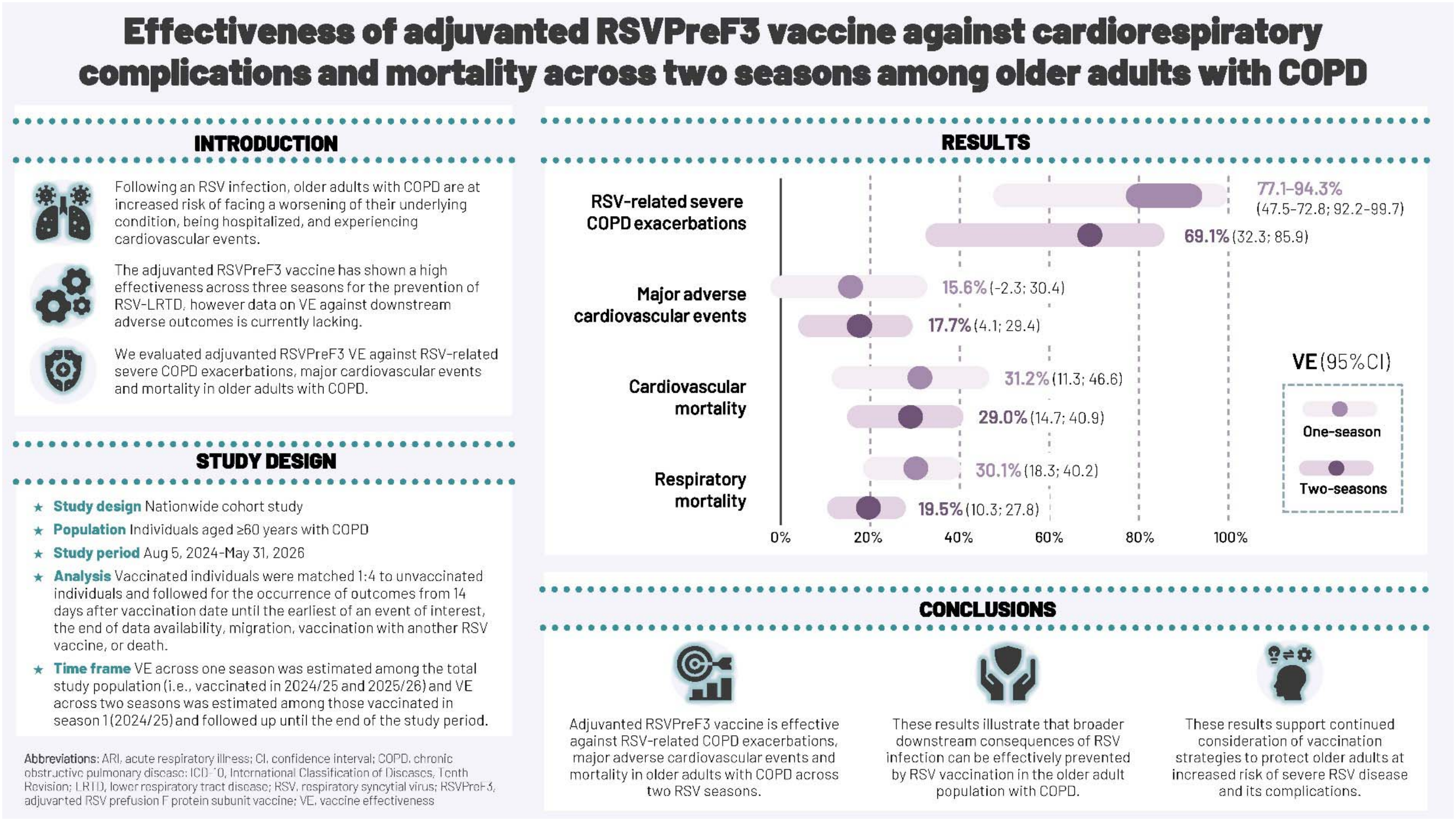

**Plain Language Summary:** *What is the context:*

- Respiratory syncytial virus (RSV) is a common virus that often causes cold-like symptoms, but in older adults it can lead to serious lung infection and death.
- People aged 60 years and older are more likely to have severe illness because the body’s immune defenses weaken with age and many have long-term health problems.
- In patients with chronic obstructive pulmonary disease (COPD), RSV can inflame the lungs and worsen breathing, which may trigger severe exacerbations (flare-ups), pneumonia, and other adverse outcomes.
- An RSV infection is also linked to a higher risk of heart failure and stroke.
- RSV vaccines for older adults became available recently, but most studies have mainly looked at RSV-related hospital stays, but not at the wider health problems that can follow RSV infection.

*What is new:*

- This nationwide Danish cohort study used linked health registers to compare older adults with COPD who received the adjuvanted RSVPreF3 vaccine with similar adults who did not receive an RSV vaccine.
- Across two RSV seasons, vaccinated people had fewer RSV-related severe exacerbations and pneumonia.
- Vaccinated people also had fewer overall cardiovascular events, and were less likely to die from cardiovascular, respiratory, and all-causes.

*What is the impact:*

- These findings suggest that RSV vaccination in older adults with COPD helps prevent not only RSV illness itself, but also serious health problems such as severe exacerbations, heart-related complications, and death.
- This supports continued consideration of vaccination strategies for older adults with COPD, who are at higher risk of severe RSV disease and related complications.

## Introduction

Respiratory syncytial virus (RSV) usually causes mild upper respiratory symptoms, such as nasal congestion or sore throat, but may also result in lower respiratory tract infection, with cough, dyspnea, and sputum.^1,2^ In more severe cases, patients may face pneumonia, hospitalization, or death.^2,3^ Because of age-related declines in immune function and the increased prevalence of chronic underlying conditions, older adults experience a disproportionately high burden of RSV infections^4–6^ and are particularly susceptible to severe outcomes following RSV infection, such as lower respiratory tract disease (LRTD), pneumonia, or RSV-related hospitalization.^7^ In older adults, an increased risk of adverse cardiovascular events, especially ischemic stroke and hospitalization for heart failure, was also reported following a positive RSV test.^8^

Adults with underlying conditions, notably cardiopulmonary diseases, are also at increased risk for severe adverse outcomes related to RSV as well as consequent death.^4^ Particularly, chronic obstructive pulmonary disease (COPD) is an important risk factor for severe RSV disease.^5,9,10^ In patients with COPD, RSV frequently triggers severe, potentially life-threatening complications. By inducing deep lung inflammation and reducing pulmonary function, it can lead to acute COPD exacerbations, pneumonia, respiratory failure, and elevate short- and long-term risks for cardiovascular events.^1,11–18^ Adults with COPD are ten times more frequently hospitalized following an RSV infection than adults without COPD,^10,19^ and when hospitalized, these patients have frequent exacerbations of their COPD (in >83% of patients) and high in-hospital case fatality rates (from 3% to 18% of patients).^19^

Therefore, RSV prevention is particularly relevant among older adults with COPD.^10,14^ In 2023, the first RSV vaccines for older adults were approved, including the adjuvanted RSV prefusion F protein subunit vaccine (RSVPreF3, AREXVY, GSK), for the protection of adults against LRTD caused by RSV.^20^ Clinical trials have demonstrated a high efficacy against LRTD due to RSV.^21,22^ The protection conferred by this vaccine was shown to persist across multiple RSV seasons.^21,22^ Efficacy has also been demonstrated in individuals with underlying medical conditions, including chronic cardiorespiratory conditions.^23,24^

Most post-licensure effectiveness studies have focused mainly on RSV-associated hospitalization,^25,26^ with little evidence regarding the impact of RSV vaccination on downstream adverse outcomes associated with RSV infection, although recent publications have begun to assess this topic.^27,28^ Recently, we have shown a 100% effectiveness of the adjuvanted RSVPreF3 vaccine against RSV-coded hospitalizations across one season in COPD patients.^29^ Other RSV-related outcomes, such as pneumonia and COPD exacerbations, were also less frequent in adults vaccinated with the adjuvanted RSVPreF3 vaccine compared with matched unvaccinated peers.^29^ Since then, a new season of data has become available.

Understanding whether RSV vaccination can help prevent severe downstream adverse outcomes in vulnerable populations has a great public health relevance. Therefore, further evidence in patients with COPD, who are disproportionately affected by RSV infection, together with an evaluation of broader outcomes, is needed to provide a more comprehensive understanding of the clinical and public health impact of RSV vaccination.

In this study, we evaluated the effectiveness of adjuvanted RSVPreF3 vaccination against downstream cardiorespiratory outcomes across two consecutive RSV seasons, including COPD exacerbations, cardiovascular events, and mortality among adults aged ≥60 years with COPD.

## Material and Methods

### Study Design and Setting

This study was a nationwide cohort study that included all patients with COPD and aged ≥60 years in Denmark that were vaccinated with the adjuvanted RSVPreF3 vaccine during two RSV seasons, from August 2024 to April 2025 and from August 2025 to April 2026 (inclusion period). Vaccinated individuals were matched 1:4 to unvaccinated individuals. The index date was the date of adjuvanted RSVPreF3 vaccination for vaccinated individuals, and matched unvaccinated individuals had the same index date as their matched vaccinated counterparts. Individuals were followed up for outcomes from 14 days after index date until the earliest of an event of interest, vaccination with another RSV vaccine, migration, end of data availability (May 31, 2026), or death.

### Data Sources

Individuals vaccinated with the adjuvanted RSVPreF3 vaccine, other RSV vaccines, and non-RSV vaccines were identified using the Danish Vaccination Register (DDV). Prescription medication use (both for baseline characteristics and clinical outcomes) was captured with Anatomical Therapeutic Chemical (ATC) codes from the National Prescription Register (LSR). Primary and secondary International Classification of Diseases, Tenth Revision (ICD-10) codes for each contact with a hospital were retrieved from the Danish National Patient Register (DNPR). Individuals with COPD were identified through DNPR and LSR. Individuals with asthma and diabetes were identified using the Danish Register of Selected Chronic Diseases, which combines data from LSR and DNPR. Data on sex, date of birth, region of residence, and date of death was acquired from the Danish Civil Registration System. Data on migration was obtained from the Immigration Register. Socioeconomic status was derived from the Income Register, and highest attained educational levels from the Education Register. RSV-positive laboratory-confirmed test results were identified using the Danish Microbiology Database (MiBa). The Cause of Death Register was also used to identify respiratory and cardiovascular deaths.

### Study Population

Eligible individuals were all those aged ≥60 years living with COPD in Denmark during RSV seasons 2024/25 and 2025/26. COPD was identified using ICD-10 codes and ATC codes (see also ‘Data sources’). In addition, individuals were considered to have COPD if they had a hospital contact with a primary or secondary J44 diagnosis code, and/or if they had ≥2 purchases on two different days of prescription medication used in the treatment of COPD (including ATC codes R03AC18, R03AC19, R03AL02, R03AL03, R03AL04, R03AL05, R03AL06, R03AL07, R03AL08, R03AL11, R03BB05, R03BB06, or R03BB07). Individuals with incongruent information regarding their vaccination status (i.e., not present in the DDV) were excluded from the study.

### Exposure Assessment

Vaccinated individuals were those who received the adjuvanted RSVPreF3 vaccine during the inclusion period and no other RSV vaccine prior to adjuvanted RSVPreF3 vaccination. Vaccinated individuals who received a second vaccination were censored at the date of that second vaccination. Unvaccinated individuals were those who did not have any RSV vaccination at the time of index date.

Unvaccinated individuals receiving the adjuvanted RSVPreF3 vaccine later during the study period were eligible to enter the vaccinated cohort.

### Outcome Definition

Outcomes were identified based on ICD-10 codes (see Supplemental Table S1) and evaluated from 14 days post index date until the earliest of an event of interest, vaccination with another RSV vaccine, migration, end of data availability (May 31, 2026), or death.

Outcomes included RSV-related severe COPD exacerbation, RSV-related asthma exacerbation, RSV-related pneumonia, all-cause major adverse cardiovascular event (MACE, which included hospitalization for heart failure, myocardial infarction, unstable angina, stroke or cardiovascular mortality), RSV-related and all-cause mortality, and cardiovascular and respiratory mortality. A full list of outcomes and definitions is provided in Supplemental Table S1.

An event was considered to be RSV-related if it occurred within 28 days after or up to 48 hours before an RSV-coded hospitalization or a laboratory-confirmed RSV-positive test.

### Matching and Covariates

Each vaccinated individual was matched in a 1:4 ratio to unvaccinated individuals without replacement using a risk-set sampling approach. The matching approach was a mix of exact matching (for age, sex, and number and type of COPD exacerbations in the previous year) and propensity score-based nearest-neighbor matching. Propensity score was estimated using a logistic regression for comorbidity profile (Charlson comorbidity index, asthma, diabetes, chronic heart failure, chronic kidney disease, and immunocompromised status) in the 10 years prior to index date, occurrence of any hospitalization during the previous year, COPD treatment type in the previous year, educational level prior to index date, region of residence as of index date, vaccination with influenza, coronavirus 2019 disease [COVID-19] vaccines in the season prior to index date, and pneumococcal vaccination in the 5 years prior to index date.

### Statistical Analysis

Baseline characteristics presenting as dichotomous and multinomial variables were reported as counts and proportions, continuous variables were shown as means and standard deviations (SDs). Differences in baseline characteristics between vaccinated and unvaccinated individuals were assessed using chi-squared tests, t-tests, and standardized mean differences (SMDs). A SMD <0.1 was considered as a negligible difference between groups.

Time-to-event outcomes were evaluated using Cox proportional hazards models. Vaccine effectiveness was estimated as (1 − hazard ratio) x 100. When <5 events were observed, vaccine effectiveness was calculated as (1 − incidence rate ratios) x 100. Due to data protection rules, it was not possible to report on <5 units; therefore, a range of 1–4 was used to estimate vaccine effectiveness and respective 95% CI. In this case, two-sided exact confidence intervals (CIs) were calculated using the Poisson method for potential scenarios including 1 or 4 events and presented as an interval. When no events were observed, a one-sided test was used to calculate the upper CI limit.

One-season vaccine effectiveness (overall and stratified by season) and two-season vaccine effectiveness were estimated. For the overall one-season vaccine effectiveness, individuals vaccinated in each season were assessed for outcomes during the same season vaccination occurred, and overall one-season vaccine effectiveness was calculated combining the two groups of individuals. The one-season vaccine effectiveness was also estimated separately for each season (2024/25 season and 2025/26 season). The two-season vaccine effectiveness was estimated in individuals vaccinated during the 2024/25 season, and their outcomes were assessed from 14 days after index date (August 2024–April 2025) through May of 2026 (Figure 1).

**Figure 1.**
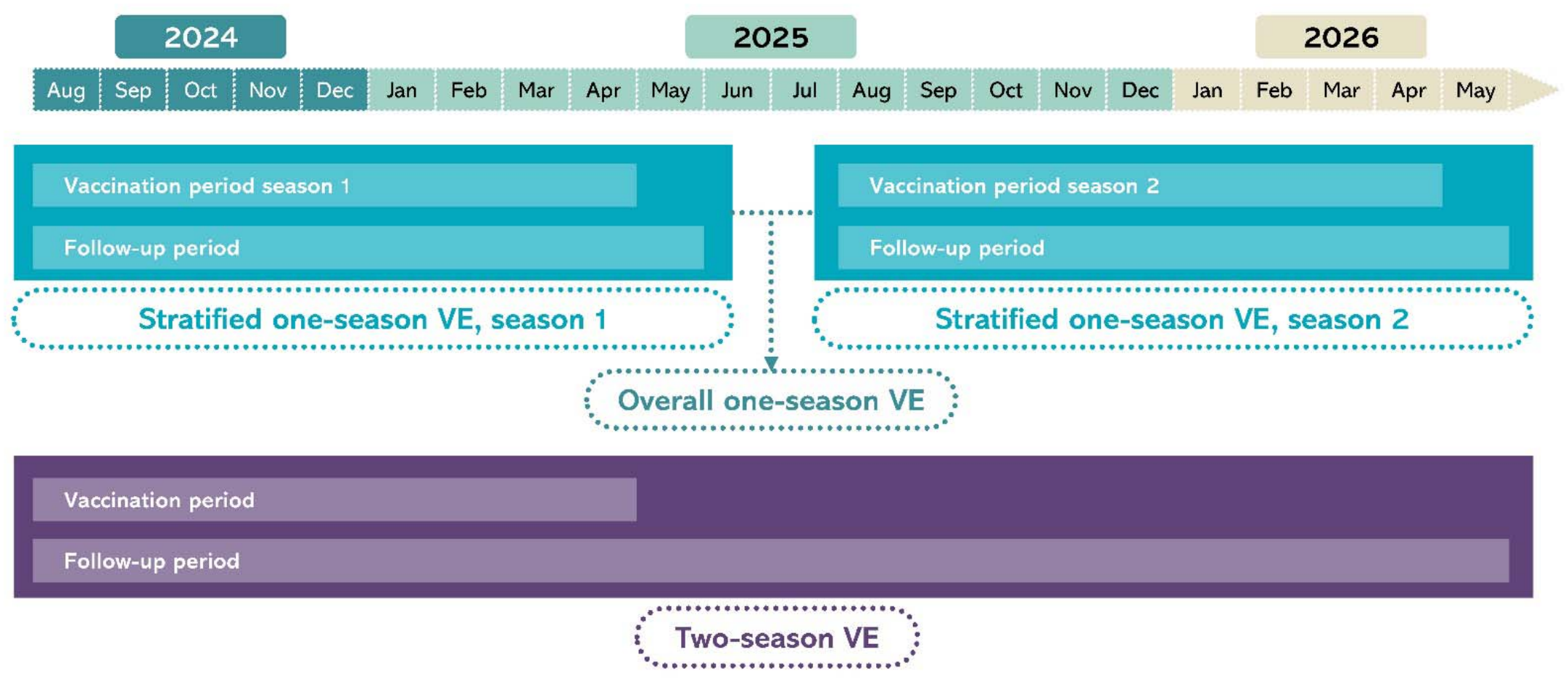
Seasonal Analyses Conducted and Time Periods Included. **Abbreviations:** VE, vaccine effectiveness. [ALT text: A line graph illustrating the timeline of the one-season and two-season analyses, showing the vaccination periods and follow-up periods over the months, from August 2024 to May 2026.]

## Results

During the study period, we identified 139,244 eligible individuals, of which 11,552 received the adjuvanted RSVPreF3 vaccine (Figure 2). Baseline sociodemographic and clinical characteristics of study population before matching are presented in Table 1. Both vaccinated and unvaccinated groups included slightly more female (55.2% and 52.2%, respectively) than male individuals and had comparable mean ages (74.5 and 74.3 years, respectively). However, the unvaccinated group included more younger (aged 60–64 years) and older individuals (aged ≥85 years) than the vaccinated group, fewer of them had been vaccinated against influenza and COVID-19, and they also had had fewer COPD exacerbations in the year before inclusion (Table 1).

**Figure 2.**
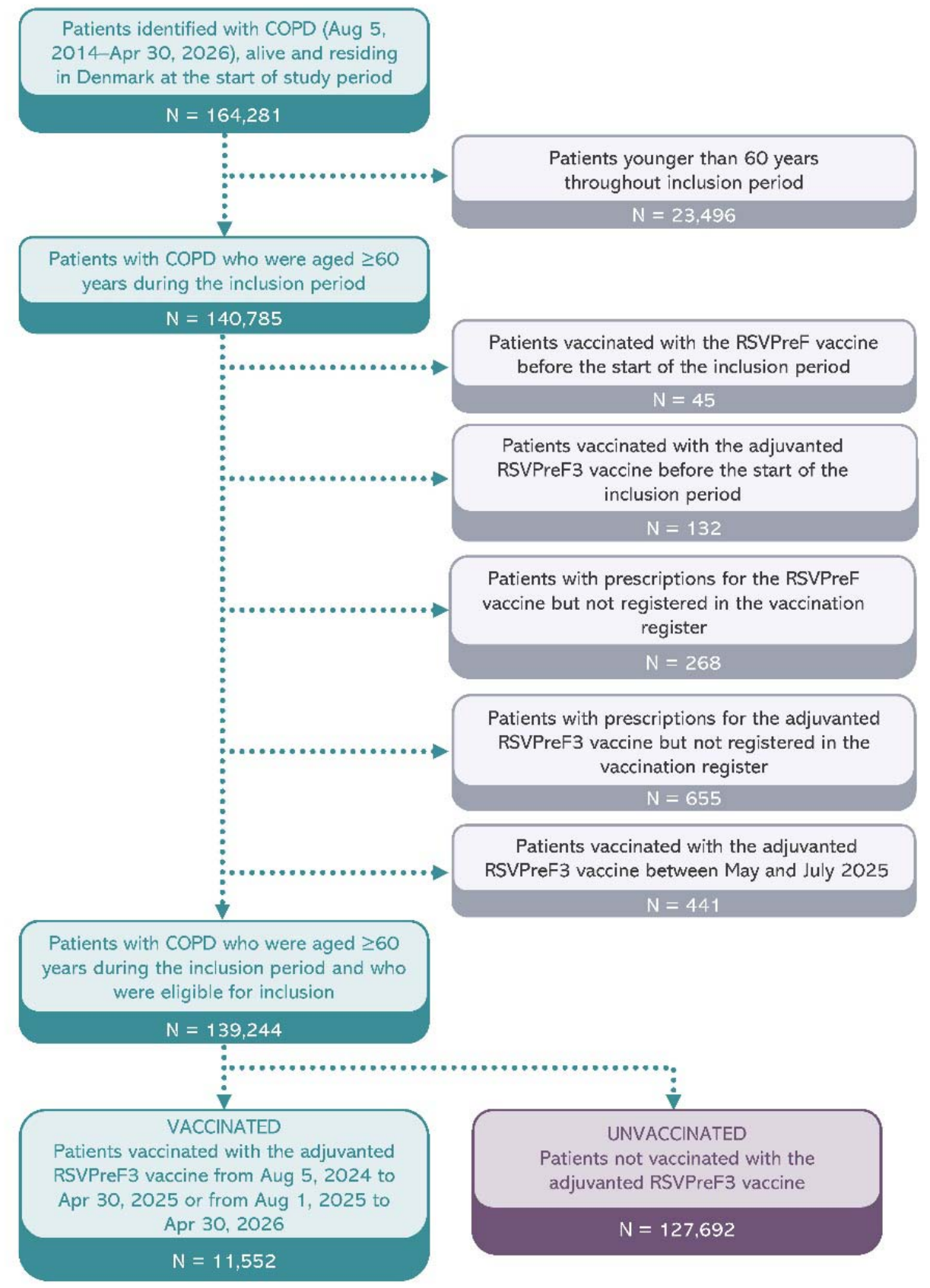
Study Flow Chart. **Abbreviations:** COPD, chronic obstructive pulmonary disease; N/n, number; RSV, respiratory syncytial virus. [ALT text: A graph with boxes showing the patient attrition in the analysis, starting from 164,281 adults with COPD identified during the study period, and ending with eligible vaccinated and unvaccinated patients with COPD.]

**Table 1.** Baseline Sociodemographic and Clinical Characteristics of Individuals Aged ≥60 Years with COPD Vaccinated with Adjuvanted RSVPreF3 Vaccine and Unvaccinated Individuals (No RSV Vaccine).

|  | **Vaccinated in 2024/25 or 2025/26** | **Unvaccinated** | **SMD** | **p-value** |
|---|---|---|---|---|
| N (%) | 11,552 (100.0%) | 127,692 (100.0%) |  |  |
| **Sex, n (%)** |  |  | 0.06 | <0.001 |
| Male | 5,175 (44.8%) | 61,012 (47.8%) |  |  |
| Female | 6,377 (55.2%) | 66,680 (52.2%) |  |  |
| **Age in years, mean (SD)** | 74.5 (7.2) | 74.3 (8.6) | 0.03 | 0.003 |
| **Distribution of age, n (%)** |  |  | 0.11 | <0.001 |
| 60–64 | 1,206 (10.4%) | 21,527 (16.9%) |  |  |
| 65–69 | 2,122 (18.4%) | 21,520 (16.9%) |  |  |
| 70–74 | 2,721 (23.6%) | 24,189 (18.9%) |  |  |
| 75–79 | 2,781 (24.1%) | 26,112 (20.4%) |  |  |
| 80–84 | 1,873 (16.2%) | 19,334 (15.1%) |  |  |
| ≥85 | 849 (7.3%) | 15,010 (11.8%) |  |  |
| **Ethnicity, n (%)** |  |  | 0.13 | <0.001 |
| Danish | 11,236 (97.3%) | 120,396 (94.3%) |  |  |
| Scandinavian (excl. Danish) | 92 (0.8%) | 957 (0.7%) |  |  |
| European (excl. Scandinavian) | 159 (1.4%) | 3,909 (3.1%) |  |  |
| Rest of world or unknown | 65 (0.6%) | 2,430 (1.9%) |  |  |
| **Region of residence in Denmark, n (%)** |  |  | 0.14 | <0.001 |
| North | 2,077 (18.0%) | 14,740 (11.5%) |  |  |
| Central | 3,174 (27.5%) | 27,924 (21.9%) |  |  |
| Southern | 2,782 (24.1%) | 30,795 (24.1%) |  |  |
| Capital | 2,105 (18.2%) | 32,174 (25.2%) |  |  |
| Zealand | 1,414 (12.2%) | 22,059 (17.3%) |  |  |
| **Marital status, n (%)** |  |  | 0.12 | <0.001 |
| Unmarried | 1,041 (9.0%) | 14,508 (11.4%) |  |  |
| Married | 6,103 (52.8%) | 56,611 (44.3%) |  |  |
| Divorced | 2,241 (19.4%) | 28,848 (22.6%) |  |  |
| Widow/Widower | 2,167 (18.8%) | 27,725 (21.7%) |  |  |
| **Highest educational level attained, n (%)** |  |  | 0.07 | <0.001 |
| Primary | 4,100 (35.5%) | 50,749 (39.7%) |  |  |
| Secondary | 5,030 (43.5%) | 53,227 (41.7%) |  |  |
| Short/medium-term higher | 1,864 (16.1%) | 16,990 (13.3%) |  |  |
| Long-term higher | 363 (3.1%) | 3,416 (2.7%) |  |  |
| Unknown | 195 (1.7%) | 3,310 (2.6%) |  |  |
| **Income in the year prior to the start of the inclusion period, n (%)** |  |  | 0.09 | <0.001 |
| <EUR 20,000 | 475 (4.1%) | 7,210 (5.6%) |  |  |
| EUR 20,000–34,999 | 5,284 (45.7%) | 63,545 (49.8%) |  |  |
| EUR 35,000–54,999 | 3,709 (32.1%) | 41,405 (32.4%) |  |  |
| ≥EUR 55,000 | 1,312 (11.4%) | 14,486 (11.3%) |  |  |
| Unknown | 772 (6.7%) | 1,046 (0.8%) |  |  |
| **COPD exacerbation in year prior to inclusion period, n (%)** |  |  | 0.32 | <0.001 |
| No exacerbations | 7,179 (62.1%) | 101,125 (79.2%) |  |  |
| 1 moderate exacerbation | 1,870 (16.2%) | 13,122 (10.3%) |  |  |
| ≥2 moderate exacerbations and/or severe exacerbation | 2,503 (21.7%) | 13,445 (10.5%) |  |  |
| **Hospital and health care contact, n (%)** |  |  |  |  |
| RSV hospital contact in the previous season, n (%) | 64 (0.6%) | 129 (0.1%) | 0.08 | <0.001 |
| ARI hospital contact in the previous season, n (%) | 1,156 (10.0%) | 8,715 (6.8%) | 0.11 | <0.001 |
| A healthcare contact in the 3 months prior to start of inclusion period, n (%) | 11,290 (97.7%) | 116,741 (91.4%) | 0.28 | <0.001 |
| All-cause hospitalization in year prior to start of inclusion period, n (%) | 3,197 (27.7%) | 33,152 (26.0%) | 0.04 | <0.001 |
| **Vaccination history (non-RSV), n (%)** |  |  |  |  |
| Receipt of influenza vaccine in the previous season, n (%) | 10,291 (89.1%) | 95,349 (74.7%) | 0.38 | <0.001 |
| Receipt of pneumococcus vaccine within five years of start of inclusion period, n (%) | 8,120 (70.3%) | 93,748 (73.4%) | 0.07 | <0.001 |
| Receipt of COVID-19 vaccine in the previous season, n (%) | 10,088 (87.3%) | 92,118 (72.1%) | 0.38 | <0.001 |
| **Presence of comorbidities**<sup>a</sup>**, n (%)** |  |  |  |  |
| Advanced liver disease | 236 (2.0%) | 3,385 (2.7%) | 0.04 | <0.001 |
| Any chronic respiratory/pulmonary disease (except COPD and asthma) | 844 (7.3%) | 6,938 (5.4%) | 0.08 | <0.001 |
| Asthma | 6,332 (54.8%) | 60,338 (47.3%) | 0.15 | <0.001 |
| Chronic heart failure | 818 (7.1%) | 10,864 (8.5%) | 0.05 | <0.001 |
| Chronic kidney disease | 358 (3.1%) | 5,534 (4.3%) | 0.07 | <0.001 |
| Diabetes | 1,747 (15.1%) | 22,959 (18.0%) | 0.08 | <0.001 |
| HIV/AIDS | 13 (0.1%) | 178 (0.1%) | 0.01 | 0.538 |
| Immunocompromised | 1,455 (12.6%) | 14,594 (11.4%) | 0.04 | <0.001 |
| MACE | 1,034 (9.0%) | 15,119 (11.8%) | 0.09 | <0.001 |
| **Charlson Comorbidity Index (CCI) score, n (%)** |  |  | 0.09 | <0.001 |
| 0 | 2,519 (21.8%) | 32,030 (25.1%) |  |  |
| 1–2 | 7,239 (62.7%) | 72,857 (57.1%) |  |  |
| 3–4 | 1,610 (13.9%) | 19,724 (15.4%) |  |  |
| ≥5 | 184 (1.6%) | 3,081 (2.4%) |  |  |

**Notes:**
<sup>a</sup>Comorbidity status was assessed based on diagnoses recorded in the 10 years prior to the start of the inclusion period.
**Abbreviations:** ARI, acute respiratory infection; COPD, chronic obstructive pulmonary disease; COVID-19, coronavirus 2019 disease; EUR, euros; HIV/AIDS, human immunodeficiency virus/acquired immunodeficiency syndrome; MACE, major adverse cardiovascular event; N/ n, number; RSV, respiratory syncytial virus; SMD, standardized mean difference; SD, standard deviation.

Among the 11,552 vaccinated individuals included in the study, 7,447 were vaccinated during season 2024/25 and 4,105 during season 2025/26, and >99.9% could be matched with 4 unvaccinated counterparts. Therefore, the one-season analysis included 11,552 vaccinated and 46,207 matched unvaccinated individuals (median follow-up time: 184 and 172 days, respectively); the two-season analysis included 7,447 vaccinated and 29,788 matched unvaccinated individuals (median follow-up time: 538 and 495 days, respectively). After matching, the vaccinated and unvaccinated groups were well-balanced, with SMDs <0.1 for all baseline sociodemographic and clinical characteristics (Table 2), for populations included in the one-season analyses overall and separately, and in the two-season analysis.

**Table 2.** Baseline Sociodemographic and Clinical Characteristics of Individuals Aged ≥60 Years with COPD Vaccinated with Adjuvanted RSVPreF3 Vaccine and Matched Unvaccinated Individuals (No RSV Vaccine) Included in the One- and Two-season Vaccine Effectiveness Analysis.

|  | Vaccinated<br>in 2024/25<sup>a</sup> | Matched unvaccinated<sup>a</sup> | SMD | Vaccinated in 2025/26<sup>b</sup> | Matched unvaccinated<sup>b</sup> | SMD | Vaccinated<br>in 2024/25 or 2025/26<sup>c</sup> | Matched unvaccinated<sup>c</sup> | SMD |
|---|---|---|---|---|---|---|---|---|---|
| N (%) | 7,447<br>(100.0%) | 29,788<br>(100.0%) |  | 4,105<br>(100.0%) | 16,419<br>(100.0%) |  | 11,552<br>(100.0%) | 46,207<br>(100.0%) |  |
| **Sex, n (%)** |  |  | 0.00 |  |  | 0.00 |  |  | 0.00 |
| Male | 3,357<br>(45.1%) | 13,428<br>(45.1%) |  | 1,818<br>(44.3%) | 7,271<br>(44.3%) |  | 5,175<br>(44.8%) | 20,699<br>(44.8%) |  |
| Female | 4,090<br>(54.9%) | 16,360<br>(54.9%) |  | 2,287<br>(55.7%) | 9,148<br>(55.7%) |  | 6,377<br>(55.2%) | 25,508<br>(55.2%) |  |
| **Age in years, mean (SD)** | 74.5<br>(7.1) | 74.5<br>(7.1) | 0.00 | 74.6<br>(7.4) | 74.6<br>(7.4) | 0.00 | 74.5<br>(7.2) | 74.5<br>(7.2) | 0.00 |
| **Distribution of age, n (%)** |  |  | 0.00 |  |  | 0.00 |  |  | 0.00 |
| 60–64 | 744<br>(10.0%) | 2,944<br>(9.9%) |  | 462<br>(11.3%) | 1,845<br>(11.2%) |  | 1,206<br>(10.4%) | 4,789<br>(10.4%) |  |
| 65–69 | 1,387<br>(18.6%) | 5,573<br>(18.7%) |  | 735<br>(17.9%) | 2,978<br>(18.1%) |  | 2,122<br>(18.4%) | 8,551<br>(18.5%) |  |
| 70–74 | 1,805<br>(24.2%) | 7,175<br>(24.1%) |  | 916<br>(22.3%) | 3,622<br>(22.1%) |  | 2,721<br>(23.6%) | 10,797<br>(23.4%) |  |
| 75–79 | 1,802<br>(24.2%) | 7,260<br>(24.4%) |  | 979<br>(23.8%) | 3,910<br>(23.8%) |  | 2,781<br>(24.1%) | 11,170<br>(24.2%) |  |
| 80–84 | 1,169<br>(15.7%) | 4,696<br>(15.8%) |  | 704<br>(17.1%) | 2,804<br>(17.1%) |  | 1,873<br>(16.2%) | 7,500<br>(16.2%) |  |
| ≥85 | 540<br>(7.3%) | 2,140<br>(7.2%) |  | 309<br>(7.5%) | 1,260<br>(7.7%) |  | 849<br>(7.3%) | 3,400<br>(7.4%) |  |
| **Ethnicity, n (%)** |  |  | 0.05 |  |  | 0.07 |  |  | 0.06 |
| Danish | 7,243<br>(97.3%) | 28,660<br>(96.2%) |  | 3,993<br>(97.3%) | 15,731<br>(95.8%) |  | 11,236<br>(97.3%) | 44,391<br>(96.1%) |  |
| Scandinavian (excl. Danish) | 70<br>(0.9%) | 250<br>(0.8%) |  | 22<br>(0.5%) | 119<br>(0.7%) |  | 92<br>(0.8%) | 369<br>(0.8%) |  |
| European (excl. Scandinavian) | 91<br>(1.2%) | 577<br>(1.9%) |  | 68<br>(1.7%) | 355<br>(2.2%) |  | 159<br>(1.4%) | 932<br>(2.0%) |  |
| Rest of world or unknown | 43<br>(0.6%) | 301<br>(1.0%) |  | 22<br>(0.5%) | 214<br>(1.3%) |  | 65<br>(0.6%) | 515<br>(1.1%) |  |
| **Region of residence in Denmark, n (%)** |  |  | 0.03 |  |  | 0.05 |  |  | 0.02 |
| North | 1,260<br>(16.9%) | 5,432<br>(18.2%) |  | 817<br>(19.9%) | 2,709<br>(16.5%) |  | 2,077<br>(18.0%) | 8,141<br>(17.6%) |  |
| Central | 2,024<br>(27.2%) | 8,412<br>(28.2%) |  | 1,150<br>(28.0%) | 4,925<br>(30.0%) |  | 3,174<br>(27.5%) | 13,337<br>(28.9%) |  |
| Southern | 1,819<br>(24.4%) | 7,234<br>(24.3%) |  | 963<br>(23.5%) | 3,586<br>(21.8%) |  | 2,782<br>(24.1%) | 10,820<br>(23.4%) |  |
| Capital | 1,427<br>(19.2%) | 5,141<br>(17.3%) |  | 678<br>(16.5%) | 2,976<br>(18.1%) |  | 2,105<br>(18.2%) | 8,117<br>(17.6%) |  |
| Zealand | 917<br>(12.3%) | 3,569<br>(12.0%) |  | 497<br>(12.1%) | 2,223<br>(13.5%) |  | 1,414<br>(12.2%) | 5,792<br>(12.5%) |  |
| **Marital status, n (%)** |  |  | 0.06 |  |  | 0.08 |  |  | 0.07 |
| Unmarried | 665<br>(8.9%) | 2,892<br>(9.7%) |  | 376<br>(9.2%) | 1,781<br>(10.8%) |  | 1,041<br>(9.0%) | 4,673<br>(10.1%) |  |
| Married | 3,965<br>(53.2%) | 14,579<br>(48.9%) |  | 2,138<br>(52.1%) | 7,660<br>(46.7%) |  | 6,103<br>(52.8%) | 22,239<br>(48.1%) |  |
| Divorced | 1,432<br>(19.2%) | 6,246<br>(21.0%) |  | 809<br>(19.7%) | 3,705<br>(22.6%) |  | 2,241<br>(19.4%) | 9,951<br>(21.5%) |  |
| Widow/Widower | 1,385<br>(18.6%) | 6,071<br>(20.4%) |  | 782<br>(19.0%) | 3,273<br>(19.9%) |  | 2,167<br>(18.8%) | 9,344<br>(20.2%) |  |
| **Highest educational level attained, n (%)** |  |  | 0.03 |  |  | 0.02 |  |  | 0.03 |
| Primary | 2,579<br>(34.6%) | 10,666<br>(35.8%) |  | 1,521<br>(37.1%) | 6,201<br>(37.8%) |  | 4,100<br>(35.5%) | 16,867<br>(36.5%) |  |
| Secondary | 3,206<br>(43.1%) | 13,193<br>(44.3%) |  | 1,824<br>(44.4%) | 7,372<br>(44.9%) |  | 5,030<br>(43.5%) | 20,565<br>(44.5%) |  |
| Short/medium-term higher | 1,272<br>(17.1%) | 4,684<br>(15.7%) |  | 592<br>(14.4%) | 2,178<br>(13.3%) |  | 1,864<br>(16.1%) | 6,862<br>(14.9%) |  |
| Long-term higher | 271<br>(3.6%) | 794<br>(2.7%) |  | 92<br>(2.2%) | 275<br>(1.7%) |  | 363<br>(3.1%) | 1,069<br>(2.3%) |  |
| Unknown | 119<br>(1.6%) | 451<br>(1.5%) |  | 76<br>(1.9%) | 393<br>(2.4%) |  | 195<br>(1.7%) | 844<br>(1.8%) |  |
| **Income in the year prior to the start of the inclusion period, n (%)** |  |  | 0.03 |  |  | 0.03 |  |  | 0.03 |
| < EUR 20,000 | 350<br>(4.7%) | 1,536<br>(5.2%) |  | 125<br>(3.1%) | 539<br>(3.3%) |  | 475<br>(4.1%) | 2,075<br>(4.5%) |  |
| EUR 20,000–34,999 | 3,695<br>(49.6%) | 15,279<br>(51.3%) |  | 1,589<br>(38.7%) | 6,665<br>(40.6%) |  | 5,284<br>(45.7%) | 21,944<br>(47.5%) |  |
| EUR 35,000–54,999 | 2,503<br>(33.6%) | 9,938<br>(33.4%) |  | 1,206<br>(29.4%) | 4,673<br>(28.5%) |  | 3,709<br>(32.1%) | 14,611<br>(31.6%) |  |
| ≥EUR 55,000 | 899<br>(12.1%) | 3,035<br>(10.2%) |  | 413<br>(10.1%) | 1,454<br>(8.9%) |  | 1,312<br>(11.4%) | 4,489<br>(9.7%) |  |
| Unknown | - | - |  | 772<br>(18.8%) | 3,088<br>(18.8%) |  | 772<br>(6.7%) | 3,088<br>(6.7%) |  |
| **COPD exacerbation in year prior to inclusion period, n (%)** |  |  | 0.00 |  |  | 0.00 |  |  | 0.00 |
| No exacerbations | 4,585<br>(61.6%) | 18,340<br>(61.6%) |  | 2,594<br>(63.2%) | 10,376<br>(63.2%) |  | 7,179<br>(62.1%) | 28,716<br>(62.1%) |  |
| 1 moderate exacerbation | 1,200<br>(16.1%) | 4,800<br>(16.1%) |  | 670<br>(16.3%) | 2,680<br>(16.3%) |  | 1,870<br>(16.2%) | 7,480<br>(16.2%) |  |
| ≥2 moderate exacerbations and/or severe exacerbation | 1,662<br>(22.3%) | 6,648<br>(22.3%) |  | 841<br>(20.5%) | 3,363<br>(20.5%) |  | 2,503<br>(21.7%) | 10,011<br>(21.7%) |  |
| **Hospital and health care contact, n (%)** |  |  |  |  |  |  |  |  |  |
| RSV hospital contact in the previous season, n (%) | 34<br>(0.5%) | 46<br>(0.2%) | 0.05 | 30<br>(0.7%) | 38<br>(0.2%) | 0.07 | 64<br>(0.6%) | 84<br>(0.2%) | 0.06 |
| ARI hospital contact in the previous season, n (%) | 769<br>(10.3%) | 2,664<br>(8.9%) | 0.05 | 387<br>(9.4%) | 1,544<br>(9.4%) | 0.00 | 1,156<br>(10.0%) | 4,208<br>(9.1%) | 0.03 |
| A healthcare contact in the 3 months prior to start of inclusion period, n (%) | 7,290<br>(97.9%) | 28,443<br>(95.5%) | 0.13 | 4,000<br>(97.4%) | 15,566<br>(94.8%) | 0.14 | 11,290<br>(97.7%) | 44,009<br>(95.2%) | 0.14 |
| All-cause hospitalization in year prior to start of inclusion period, n (%) | 2,084<br>(28.0%) | 8,242<br>(27.7%) | 0.01 | 1,113<br>(27.1%) | 5,011<br>(30.5%) | 0.08 | 3,197<br>(27.7%) | 13,253<br>(28.7%) | 0.02 |
| **Vaccination history (non-RSV), n (%)** |  |  |  |  |  |  |  |  |  |
| Receipt of influenza vaccine in the previous season, n (%) | 6,810<br>(91.4%) | 27,308<br>(91.7%) | 0.01 | 3,481<br>(84.8%) | 13,555<br>(82.6%) | 0.06 | 10,291<br>(89.1%) | 40,863<br>(88.4%) | 0.02 |
| Receipt of COVID-19 vaccine in the previous season, n (%) | 6,703<br>(90.0%) | 26,737<br>(89.8%) | 0.01 | 3,385<br>(82.5%) | 13,137<br>(80.0%) | 0.06 | 10,088<br>(87.3%) | 39,874<br>(86.3%) | 0.03 |
| Receipt of pneumococcus vaccine within five years of start of inclusion period, n (%) | 6,089<br>(81.8%) | 24,786<br>(83.2%) | 0.04 | 2,031<br>(49.5%) | 8,316<br>(50.6%) | 0.02 | 8,120<br>(70.3%) | 33,102<br>(71.6%) | 0.03 |
| **Presence of comorbidities** <sup>d</sup>**, n (%)** |  |  |  |  |  |  |  |  |  |
| Advanced liver disease | 157<br>(2.1%) | 708<br>(2.4%) | 0.02 | 79<br>(1.9%) | 415<br>(2.5%) | 0.04 | 236<br>(2.0%) | 1,123<br>(2.4%) | 0.03 |
| Any chronic respiratory/pulmonary disease (except COPD and asthma) | 587<br>(7.9%) | 2,003<br>(6.7%) | 0.04 | 257<br>(6.3%) | 998<br>(6.1%) | 0.01 | 844<br>(7.3%) | 3,001<br>(6.5%) | 0.03 |
| Asthma | 4,242<br>(57.0%) | 16,278<br>(54.6%) | 0.05 | 2,090<br>(50.9%) | 8,004<br>(48.7%) | 0.04 | 6,332<br>(54.8%) | 24,282<br>(52.6%) | 0.05 |
| Chronic heart failure | 522<br>(7.0%) | 1,849<br>(6.2%) | 0.03 | 296<br>(7.2%) | 1,149<br>(7.0%) | 0.01 | 818<br>(7.1%) | 2,998<br>(6.5%) | 0.02 |
| Chronic kidney disease | 213<br>(2.9%) | 824<br>(2.8%) | 0.01 | 145<br>(3.5%) | 729<br>(4.4%) | 0.05 | 358<br>(3.1%) | 1,553<br>(3.4%) | 0.01 |
| Diabetes | 1,131<br>(15.2%) | 4,112<br>(13.8%) | 0.04 | 616<br>(15.0%) | 2,706<br>(16.5%) | 0.04 | 1,747<br>(15.1%) | 6,818<br>(14.8%) | 0.01 |
| HIV/AIDS | 8<br>(0.1%) | 26<br>(0.1%) | 0.01 | 5<br>(0.1%) | 17<br>(0.1%) | 0.01 | 13<br>(0.1%) | 43<br>(0.1%) | 0.01 |
| Immunocompromised | 968<br>(13.0%) | 3,631<br>(12.2%) | 0.02 | 487<br>(11.9%) | 1,865<br>(11.4%) | 0.02 | 1,455<br>(12.6%) | 5,496<br>(11.9%) | 0.02 |
| MACE | 647<br>(8.7%) | 2,799<br>(9.4%) | 0.02 | 387<br>(9.4%) | 1,711<br>(10.4%) | 0.03 | 1,034<br>(9.0%) | 4,510<br>(9.8%) | 0.03 |
| **Charlson Comorbidity Index (CCI) score, n (%)** |  |  | 0.05 |  |  | 0.03 |  |  | 0.03 |
| 0 | 1,524<br>(20.5%) | 7,027<br>(23.6%) |  | 995<br>(24.2%) | 3,968<br>(24.2%) |  | 2,519<br>(21.8%) | 10,995<br>(23.8%) |  |
| 1–2 | 4,768<br>(64.0%) | 18,592<br>(62.4%) |  | 2,471<br>(60.2%) | 9,640<br>(58.7%) |  | 7,239<br>(62.7%) | 28,232<br>(61.1%) |  |
| 3–4 | 1,048<br>(14.1%) | 3,751<br>(12.6%) |  | 562<br>(13.7%) | 2,479<br>(15.1%) |  | 1,610<br>(13.9%) | 6,230<br>(13.5%) |  |
| ≥5 | 107<br>(1.4%) | 418<br>(1.4%) |  | 77<br>(1.9%) | 332<br>(2.0%) |  | 184<br>(1.6%) | 750<br>(1.6%) |  |

**Notes:**
<sup>a</sup>Included in the one-season VE analysis for the 2024/25 season and in the two-season VE analysis.
<sup>b</sup>Included in the one-season VE for the 2025/26 season analysis.
<sup>c</sup>Included in the one-season VE analysis overall.
<sup>d</sup>Comorbidity status was assessed based on diagnoses recorded in the 10 years prior to the start of the inclusion period.
**Abbreviations:** ARI, acute respiratory infection; COPD, chronic obstructive pulmonary disease; COVID-19, coronavirus 2019 disease; EUR, euros; HIV/AIDS, human immunodeficiency virus/acquired immunodeficiency syndrome; MACE, major adverse cardiovascular event; N/ n, number; RSV, respiratory syncytial virus; SMD, standardized mean difference; SD, standard deviation; VE, vaccine effectiveness.

Two-season vaccine effectiveness against RSV-related severe COPD exacerbations was 69.1% (95% CI: 32.3; 85.9) and effectiveness against respiratory mortality was 19.5% (10.3; 27.8). Two-season vaccine effectiveness against MACE was 17.7% (4.1; 29.4) and effectiveness against cardiovascular mortality was 29.0% (14.7; 40.9). Effectiveness against all-cause mortality was 30.1% (24.1; 35.7), and against both cardiovascular and respiratory mortality, 22.1% (14.1; 29.3) (Table 3).

**Table 3.** Estimated Effectiveness of Adjuvanted RSVPreF3 Vaccine Against Cardiorespiratory Outcomes and Mortality Among Individuals Aged ≥60 Years Living With COPD.

|  |  | **One-season VE (overall)** |  | **Two-season VE** |  |
|  |  | **Vaccinated** | **Matched unvaccinated** | **Vaccinated** | **Matched unvaccinated** |
|---|---|---|---|---|---|
| **RSV-related severe COPD exacerbations** | Events, n | 1–4 | 64 | 7 | 69 |
|  | Follow-up, PY | - | 20,356 | 10,438 | 34,834 |
|  | IR (95% CI), events per 1,000 PY | - | 314 (242; 402) | 67 (27; 138) | 198 (154; 251) |
|  | VE (95% CI), % | 77.1–94.3%<br>(47.5–72.8; 92.2–99.7) | (ref) | 69.1%<br>(32.3; 85.9) | (ref) |
| **RSV-related asthma exacerbations** | Events, n | 0 | 11 | 1–4 | 13 |
|  | Follow-up, PY | 5,549 | 20,367 | - | 34,862 |
|  | IR (95% CI), events per 1,000 PY | 0 (0; 54) | 54 (27; 97) | - | 37 (20; 64) |
|  | VE (95% CI), % | 100.0%<br>(0.0; 100.0) | (ref) | -2.8–74.3%<br>(-135.1–-21.9; 64.9–98.7) | (ref) |
| **RSV-related pneumonia** | Events, n | 1–4 | 52 | 1–4 | 65 |
|  | Follow-up, PY | - | 20,359 | - | 34,839 |
|  | IR (95% CI), events per 1,000 PY | - | 255 (191; 335) | - | 187 (144; 238) |
|  | VE (95% CI), % | 71.8–92.9%<br>(35.4–66.5; 90.4–99.6) | (ref) | 79.5–94.9%<br>(53.0–75.6; 93.0–99.7) | (ref) |
| **RSV-related mortality** | Events, n | 0 | 21 | 1–4 | 21 |
|  | Follow-up, PY | 5,549 | 20,369 | - | 34,870 |
|  | IR (95% CI), events per 1,000 PY | 0 (0; 54) | 103 (64; 158) | - | 60 (37; 92) |
|  | VE (95% CI), % | 100.0%<br>(47.6; 100.0) | (ref) | 36.4–84.1%<br>(-45.6–24.5; 78.3–99.2) | (ref) |
| **MACE<sup>a</sup>** | Events, n | 128 | 567 | 208 | 838 |
|  | Follow-up, PY | 5,517 | 20,255 | 10,317 | 34,447 |
|  | IR (95% CI), events per 1,000 PY | 2,320<br>(1,936; 2,759) | 2,799<br>(2,574; 3,040) | 2,016<br>(1,752; 2,310) | 2,433<br>(2,271; 2,603) |
|  | VE (95% CI), % | 15.6%<br>(-2.3; 30.4) | (ref) | 17.7%<br>(4.1; 29.4) | (ref) |
| **Cardiovascular mortality** | Events, n | 71 | 375 | 141 | 637 |
|  | Follow-up, PY | 5,549 | 20,369 | 10,439 | 34,870 |
|  | IR (95% CI), events per 1,000 PY | 1,280<br>(999; 1,614) | 1,841<br>(1,659; 2,037) | 1,351<br>(1,137; 1,593) | 1,827<br>(1,688; 1,974) |
|  | VE (95% CI), % | 31.2%<br>(11.3; 46.6) | (ref) | 29.0%<br>(14.7; 40.9) | (ref) |
| **Respiratory mortality** | Events, n | 190 | 983 | 417 | 1,645 |
|  | Follow-up, PY | 5,549 | 20,369 | 10,439 | 34,870 |
|  | IR (95% CI), events per 1,000 PY | 3,424<br>(2,955; 3,947) | 4,826<br>(4,529; 5,137) | 3,995<br>(3,620; 4,397) | 4,718<br>(4,492; 4,951) |
|  | VE (95% CI), % | 30.1%<br>(18.3; 40.2%) | (ref) | 19.5%<br>(10.3; 27.8%) | (ref) |
| **Cardiovascular and respiratory mortality** | Events, n | 236 | 1,240 | 508 | 2,082 |
|  | Follow-up, PY | 5,549 | 20,369 | 10,439 | 34,870 |
|  | IR (95% CI), events per 1,000 PY | 4,253<br>(3,728; 4,832) | 6,088<br>(5,754; 6,436) | 4,866<br>(4,452; 5,309) | 5,971<br>(5,717; 6,233) |
|  | VE (95% CI), % | 31.2%<br>(20.9; 40.2) | (ref) | 22.1%<br>(14.1; 29.3) | (ref) |
| **All-cause mortality** | Events, n | 312 | 1,904 | 697 | 3,196 |
|  | Follow-up, PY | 5,549 | 20,369 | 10,439 | 34,870 |
|  | IR (95% CI), events per 1,000 PY | 5,622<br>(5,016; 6,282) | 9,347<br>(8,932; 9,777) | 6,677<br>(6,190; 7,192) | 9,165<br>(8,850; 9,489) |
|  | VE (95% CI), % | 40.8%<br>(33.2; 47.5) | (ref) | 30.1%<br>(24.1; 35.7) | (ref) |

**Notes:**
One-season VE corresponds to the analysis with the two seasons combined.
An event was considered RSV-related when it was preceded (occurring within 28 days prior) or shortly followed (48 hours after) by an RSV-coded hospitalization or by a laboratory-confirmed RSV-positive test identified in MiBa.
<sup>a</sup>MACE included hospitalization for heart failure, myocardial infarction, unstable angina, stroke, or cardiovascular mortality.
**Abbreviations:** CI, confidence interval; COPD, chronic obstructive pulmonary disease; IR, incidence rate; MACE, major adverse cardiovascular event; MiBa, Danish Microbiology Database; N/n, number; PY, person-years; ref, reference; RSV, respiratory syncytial virus; VE, vaccine effectiveness.

A higher protection was observed in the overall one-season analysis. Vaccine effectiveness estimates against RSV-related severe COPD exacerbations ranged from 77.1% to 94.3% (95% CI: 47.5–72.8; 92.2–99.7) and vaccine effectiveness against all-cause mortality was 40.8% (33.2; 47.5) (Table 3). The one-season analysis stratified by season (2024/25 and 2025/26) yielded comparable estimates (Supplemental Table S2).

Across one or two seasons, the incidence rate of all-cause hospitalization, intensive care unit admission, sepsis, and asthma exacerbations were comparable between unvaccinated and vaccinated groups, or higher among the unvaccinated group. The incidence rate of overall COPD exacerbations was comparable between groups (Table 4).

**Table 4.** Event Rate and Confidence Intervals of Relevant Outcomes Among Individuals Aged ≥60 Years with COPD Vaccinated with Adjuvanted RSVPreF3 and Matched Unvaccinated Individuals (no RSV Vaccine).

|  | **Over one season (overall)<br>(11,552 vaccinated, 46,207 unvaccinated)** |  | **Over two seasons<br>(7,447 vaccinated, 29,788 unvaccinated)** |  |
|  | Events, n | IR (95% CI), events per 100,000 PY | Events, n | IR (95% CI), events per 100,000 PY |
|---|---|---|---|---|
| **All-cause hospitalization** |  |  |  |  |
| Vaccinated | 2,024 | 40,380 (38,643; 42,182) | 2,909 | 35,085 (33,823; 36,385) |
| Unvaccinated | 8,509 | 46,705 (45,719; 47,710) | 10,445 | 37,479 (36,765; 38,206) |
| **All-cause ICU admissions** |  |  |  |  |
| Vaccinated | 144 | 2,608 (2,199; 3,070) | 232 | 2,249 (1,969; 2,559) |
| Unvaccinated | 550 | 2,715 (2,493; 2,952) | 841 | 2,441 (2,279; 2,612) |
| **Sepsis** |  |  |  |  |
| Vaccinated | 69 | 1,247 (970; 1,578) | 116 | 1,118 (924; 1,341) |
| Unvaccinated | 344 | 1,694 (1,520; 1,883) | 535 | 1,545 (1,417; 1,682) |
| **Severe COPD exacerbations** |  |  |  |  |
| Vaccinated | 664 | 12,322 (11,404; 13,298) | 1,035 | 10,603 (9,967; 11,270) |
| Unvaccinated | 2,416 | 12,203 (11,721; 12,699) | 3,168 | 9,597 (9,266; 9,937) |
| **Moderate or severe COPD exacerbation** |  |  |  |  |
| Vaccinated | 2,693 | 57,248 (55,107; 59,453) | 3,138 | 40,728 (39,319; 42,183) |
| Unvaccinated | 9,776 | 55,619 (54,524; 56,735) | 10,724 | 40,034 (39,280; 40,799) |
| **RSV-related moderate or severe COPD exacerbation** |  |  |  |  |
| Vaccinated | 1–4 | - | 7 | 67 (27; 138) |
| Unvaccinated | 88 | 432 (347; 533) | 94 | 270 (218; 330) |
| **Asthma exacerbation** |  |  |  |  |
| Vaccinated | 319 | 5,847 (5,224; 6,526) | 347 | 3,437 (3,085; 3,819) |
| Unvaccinated | 1,371 | 6,872 (6,513; 7,246) | 1,427 | 4,242 (4,024; 4,468) |

**Abbreviations:** CI, confidence interval; COPD, chronic obstructive pulmonary disease; ICU, intensive care unit; IR, incidence rate; N/n, number; PY, person-years; RSV, respiratory syncytial virus.

## Discussion

In this nationwide cohort study, we estimated the effectiveness of the adjuvanted RSVPreF3 vaccine against cardiovascular and respiratory adverse outcomes and mortality in adults aged ≥60 years with COPD across two consecutive RSV seasons. We found high effectiveness of the vaccine against RSV-related severe COPD exacerbations, overall MACE, and mortality. To our knowledge, this study is the first to assess the effectiveness of the adjuvanted RSVPreF3 vaccine against a broad range of downstream cardiovascular and respiratory outcomes, including mortality, among older adults with COPD across two RSV seasons. It extends on previous analyses focused on RSV-specific hospitalization outcomes,^25,29^ and provides additional evidence from a high-risk population in routine clinical practice. Exacerbations of COPD are mainly caused by bacterial or viral infections^30^ and linked to airway inflammation.^13,31–33^ RSV infection is increasingly recognized as a trigger of worsening chronic disease in older adults with underlying conditions, including COPD.^11–13,19,34^ Patients with COPD are particularly vulnerable to RSV-related deterioration of their condition, due to impaired respiratory reserve and frequent multimorbidity.^19^ An explanation for the link between RSV and COPD exacerbation includes inflammation or physical blockage of the airways.^35,36^ Although RSV has been found both during stable COPD and COPD exacerbations,^36,37^ RSV detection was associated with increased inflammation markers presence.^36^ Wilkinson et al also observed a relationship between the presence of RSV in patients with COPD and a worsening of their lung function.^16^ In patients experiencing exacerbations of COPD, those with RSV had a lower forced expiratory volume in one second (FEV_1_) % predicted compared with those without RSV,^17^ indicating a higher exacerbation severity. Mucus secretion caused by RSV may also build up on this, and thus worsen cough and lung obstruction.^1,38^ In a prospective study, RSV detection was associated with an acute exacerbation in 91% of patients with COPD.^37^ In a self-controlled case series study, the risk of exacerbation in COPD patients was 23-fold higher during the first week post RSV hospitalization compared with the three weeks pre-hospitalization.^12^

In this study, we found a high effectiveness of the adjuvanted RSVPreF3 vaccine against RSV-related severe COPD exacerbations across one (77.1–94.3%), and two (69.1%) seasons in adults aged ≥60 years with COPD. In addition, older adults with COPD vaccinated with the adjuvanted RSVPreF3 vaccine presented less RSV-related moderate or severe exacerbations of COPD, strengthening the previous finding. These results are encouraging for the health management of people with COPD. Conversely, the incidence rate of all-cause COPD exacerbations was comparable in vaccinated and matched unvaccinated individuals, meaning that the protection conferred by vaccination with the adjuvanted RSVPreF3 vaccine is RSV-specific. Previously, the adjuvanted RSVPreF3 vaccine showed effectiveness across one (74.4%, 95% CI: 59.3; 83.9) and two seasons (57.6%, 95% CI: 46.1; 66.7) against RSV-related severe COPD exacerbations in adults aged ≥60 years, in a subanalysis among patients with COPD from a retrospective study of administrative health claims in the United States.^39^ Taken together, these findings are clinically meaningful for patients with COPD and collectively indicate that preventing RSV can help avert RSV-related COPD exacerbations.

Another key finding of this study was the protection against MACE and cardiovascular mortality, with an observed effectiveness of 17.7% against overall MACE and 29.0% against cardiovascular mortality, across two seasons. Similar reductions in cardiovascular outcomes have been reported following influenza vaccination among high-risk cardiovascular populations.^40,41^ Studies have found a decreased risk of myocardial infarction, cardiovascular death, and all-cause death in individuals vaccinated against influenza compared with individuals who had received a placebo.^40,41^ Cardiovascular events are associated with respiratory viral infections, including RSV.^42^ In their self-controlled case series study, Liang et al found an elevated risk for myocardial infraction and stroke following RSV-related hospitalization.^12^ Potential mechanisms include systemic inflammation, endothelial dysfunction, prothrombotic effects, and destabilization of atherosclerotic plaque, increasing the risk of stroke.^42,43^ Patients with COPD face an increased risk of severe cardiovascular events and all-cause mortality following a moderate or a severe exacerbation of COPD, especially in the month following exacerbation.^44,45^ In addition, patients with COPD also frequently have underlying cardiovascular disease, which are associated with higher rates of hospitalization and mortality.^46,47^ Therefore, interventions to mitigate the risk of cardiovascular events in patients with COPD are needed. For the first time, we show that vaccinating older adults with COPD against RSV using the adjuvanted RSVPreF3 vaccine was associated with decreased occurrences of MACE and cardiovascular mortality. By preventing RSV-related COPD exacerbations, the vaccine may confer protection against ensuing cardiovascular events and related mortality, thus translating into important public health benefits in patients with COPD.^33^ Given that cardiovascular events and mortality are substantially more common than RSV-specific outcomes, and are particularly common among patients with COPD, they impose a considerable burden at the population level.

In addition to cardiovascular mortality, adjuvanted RSVPreF3 vaccination was also associated with reduced respiratory mortality, and with reduced all-cause mortality across one (40.8%) and two (30.1%) seasons. In the previous cohort analysis across one season, the incidence rate of RSV-related mortality was 0.0 (95% CI: 0.0; 58.0) among the vaccinated and 19.2 (9.6; 34.3) among the matched unvaccinated individuals.^29^ By preventing severe RSV disease in the vulnerable population with COPD, RSV vaccination may play a role in avoiding downstream severe consequences of this disease and related mortality. These results illustrate that vaccination with the adjuvanted RSVPreF3 vaccine could potentially translate into a significant potential public health benefit for high-risk older adults.

Until now, RSV vaccine assessments have mostly focused on RSV-related hospitalizations and RSV-LRTD.^25,26^ However, the current study found that broader downstream consequences of RSV infection, such as severe COPD exacerbations, cardiovascular adverse outcomes and mortality can be effectively prevented by adjuvanted RSVPreF3 vaccination in the older adult population with COPD. These findings support targeted vaccination strategies for adults at increased risk of severe RSV disease, particularly those with COPD.

This analysis had some potential limitations, as would be expected for any observational study. First, regarding ascertainment of RSV-related outcomes, identification of RSV cases relied on ICD-10 codes and laboratory data. However, RSV testing is not performed systematically among all patients with respiratory illnesses in Denmark.^48^ Some RSV-associated events may therefore have been missed. Another shortcoming is related to the attribution of RSV-related clinical outcomes. In this study, RSV-related adverse outcomes were identified through temporal association with RSV hospitalization or laboratory-confirmed RSV infection. Yet, temporal association does not imply causality, and it is possible that some events may have occurred due to factors unrelated to RSV. These events in turn would not be prevented with vaccination, which may have led to underestimates of vaccination effectiveness. Misclassification due to coding errors could also have affected effectiveness estimates. Unlike RSV-related endpoints, all-cause mortality is not subject to misclassification, nor is it susceptible to underdiagnosis or coding errors. However, effectiveness estimates against all-cause mortality should be interpreted with caution, as this endpoint may be susceptible to healthy user bias. Therefore, vaccinated and unvaccinated individuals may inherently differ in underlying health-seeking behaviors or other unmeasured characteristics, and the potential for residual confounding cannot be ruled out, despite extensive matching based on medical history across cohorts.

Finally, some RSV-related events were rare, especially in the vaccinated population, resulting in wide CIs.

Despite these limitations, the study has several strengths. To start, this was a nationwide, population-based study using data from interconnected national registers. This design permitted an extensive follow-up and a linkage of vaccination, with complete data on laboratory results, hospitalizations, and mortality. This also maximized the number of cases captured and thus ensured to represent a thorough evaluation across the country, across two full RSV seasons. Due to these aspects, results of this study are relevant not only for Denmark, but may also be applicable to similar settings, for example, to other European countries, or industrialized countries with similar epidemiology and demographics. Next, the matching strategy, which was based on sociodemographic factors, baseline comorbidities, COPD exacerbations, vaccination history, and previous inpatient stays aimed to adjust for known, measured confounders. Lastly, this study was one of the few to assess RSV outcomes beyond traditional endpoints (i.e., RSV-related hospitalizations and RSV-LRTD), such as COPD exacerbations, cardiovascular events, and death, which are clinically relevant in the case of COPD patients.

## Conclusion

Beyond protection against RSV-related disease, adjuvanted RSVPreF3 vaccination was associated with reductions in severe COPD exacerbations, cardiovascular events, and mortality across two seasons. These findings suggest that the public health impact of RSV vaccination in older adults with COPD may extend beyond prevention of acute respiratory infection.

## Disclosures

### Ethics Approval and Informed Consent

This study was based on pseudonymized individual-level data from Danish national health registers, accessed through Statistics Denmark and the Danish Health Data Authority. In accordance with Section 14(2) of the Danish Act on Research Ethics Review of Health Research Projects, register-based studies using existing health register data without human biological material generally do not require approval from a research ethics committee. Consequently, ethics committee approval was not required for this study. No direct contact with study participants occurred, and all results were reported in aggregated form without subject identifiers.

## Author Contributions

*Conceptualization, methodology and writing (review & editing):* all authors

*Data curation, formal analysis and software:* Maria Spanggaard and Kasper Lundgren

*Project administration and visualization:* Maria João Fonseca, Maria Spanggaard and Kasper Lundgren

*Supervision:* Maria João Fonseca and Katherine Theiss-Nyland

*Validation:* Maria João Fonseca, Stanislava Bratković, Yunus Çolak,Marie Helleberg, Jørgen Vestbo, Sara Burns and Katherine Theiss-Nyland

*Writing of original draft:* Maria João Fonseca

## Consent for Publication

Not applicable. All figures are newly generated.

## Declaration of Generative AI Use

[GPT 5.2*], a large language model, was used to develop an initial draft of the plain language summary and manuscript abstract. All content was reviewed, edited, and approved by the authors, who take full responsibility for the final publication.

## Data Availability Statement

For requests for access to anonymized subject level data, please contact the corresponding author.

## Data Deposition

No data has been deposited.

## Trademark

AREXVY is a trademark owned by or licensed to the GSK group of companies.

## Data Availability

For requests for access to anonymized subject level data, please contact the corresponding author.

## Acknowledgments

The authors thank Enovalife Medical Communication Service Center for editorial assistance, publication coordination, and writing support (Isaac Radziejwoski), on behalf of GSK. The authors also thank Elisa Turriani and Rachel Reeves for the initial insights on the study concept.

