## Supplemental material for "Effectiveness of adjuvanted RSVPreF3 vaccine against cardiorespiratory complications and mortality across two seasons among older adults with COPD"

***Appendices/Supplemental Online Material***

### **Supplemental Table S1.** Definition of Included Clinical Outcomes.

| **Variable** | **Definition and time frame** | **Identification codes used** |
| --- | --- | --- |
| RSV-related severe COPD exacerbation | Time to first severe COPD exacerbation (date of admission) preceded by an RSV-coded hospitalization or by a laboratory-confirmed RSV-positive test identified in MiBa, which must have been recorded within 28 days prior to or 48 hours after the RSV-related event (date of discharge or date of RSV-positive test). Assessed from index date + 14 days until end of follow-up. | Inpatient hospital contact where the ICD-10 code J44 (including sublevels) has been registered as the primary or secondary diagnosis preceded by an RSV-coded hospitalization or by a laboratory-confirmed RSV-positive test identified in MiBa (i.e., recorded within 28 days prior to or 48 hours after the RSV-related event). |
| RSV-related asthma exacerbation | Time to first inpatient or outpatient hospital contact (date of admission) registered as the primary or secondary diagnosis preceded by an RSV-coded hospitalization or by a laboratory-confirmed RSV-positive test identified in MiBa, which must have been recorded within 28 days prior to or 48 hours after the RSV-related event (date of discharge or date of RSV-positive test). Assessed from index date + 14 days until end of follow-up. | Inpatient or outpatient hospital contact where at least one of the following ICD-10 codes (including sublevels) have been registered as the primary or secondary diagnosis: J45, J46, preceded by an RSV-coded hospitalization or by a laboratory-confirmed RSV-positive test identified in MiBa (i.e., recorded within 28 days prior to or 48 hours after the RSV-related event). |
| RSV-related pneumonia | Time to first inpatient or outpatient hospital contact (date of admission) with pneumonia preceded by an RSV-coded hospitalization or by a laboratory-confirmed RSV-positive test identified in MiBa, which must have been recorded within 28 days prior to or 48 hours after the RSV-related event (date of discharge or date of RSV-positive test). Assessed from index date + 14 days until end of follow-up. | Inpatient or outpatient hospital contact where at least one of the following ICD-10 codes (including sublevels) has been registered as the primary or secondary diagnosis: J12-J18 (including sublevels), preceded by an RSV-coded hospitalization or by a laboratory-confirmed RSV-positive test identified in MiBa (i.e., recorded within 28 days prior to or 48 hours after the RSV-related event). |
| RSV-related mortality | Time to death preceded by an RSV-coded hospitalization or by a laboratory-confirmed RSV-positive test identified in MiBa, which must have been recorded within 28 days prior death (date of discharge or date of RSV-positive test). Assessed from index date + 14 days until end of follow-up. | Death preceded by an RSV-coded hospitalization or by a laboratory-confirmed RSV-positive test identified in MiBa (i.e., recorded within 28 days prior to death). |
| MACE | Time to first inpatient or outpatient hospital contact (date of admission) with at least one of the ICD-10 codes have been registered as the primary or secondary diagnosis. Assessed from index date + 14 days until end of follow-up. | Inpatient or outpatient hospital contact where at least one of the following ICD-10 codes (including sublevels) have been registered as the primary or secondary diagnosis: I50, I20.0, I63, I64, I21, I22. |
| Cardiovascular mortality | Time to cardiovascular death. Assessed from index date + 14 days until end of follow-up. | Death due to cardiovascular disease recorded as the primary or additional cause of death (ICD-10 codes I00-I99) in the Cause of Death Register. |
| Respiratory mortality | Time to respiratory death. Assessed from index date + 14 days until end of follow-up. | Death due to respiratory disease recorded as the primary or additional cause of death (ICD-10 codes J00-J99) in the Cause of Death Register. |
| Cardiovascular and respiratory mortality | Time to respiratory or cardiovascular death. Assessed from index date + 14 days until end of follow-up. | Death due to respiratory or cardiovascular disease recorded as the primary or additional cause of death (ICD-10 codes J00-J99 or I00-I99) in the Cause of Death Register. |
| All-cause mortality | Time to death. Measured from index date + 14 days until end of follow-up. | Death. |
| All-cause hospitalization | Time to first all-cause inpatient hospital contact (date of admission).  Assessed from index date + 14 days until end of follow-up. | All-cause inpatient hospital contact. |
| All-cause ICU admissions | Time to first inpatient contact (date of admission). Assessed from index date + 14 days until end of follow-up. | Inpatient hospital contact registered with at least one of the procedure codes: NABB, NABE |
| Sepsis | Time to first inpatient or outpatient hospital contact (date of admission) with sepsis. Assessed from index date + 14 days until end of follow-up. | Inpatient or outpatient hospital contact where at least one of the following ICD-10 codes (including sublevels) have been registered as the primary or secondary diagnosis: A40, A41. |
| Severe COPD exacerbation | Time to first severe COPD exacerbation (date of admission). Assessed from index date + 14 days until end of follow-up. | Inpatient hospital contact where the ICD-10 code J44 (including sublevels) has been registered as the primary or secondary diagnosis. |
| Moderate or severe COPD exacerbation | Time to first COPD exacerbation. Assessed from index date + 14 days until end of follow-up. | Moderate COPD exacerbation: Prescription of prednisolone (ATC codes: H02AB06);  Severe COPD exacerbation: as above. |
| RSV-related moderate or severe COPD exacerbation | Time to first COPD exacerbation preceded by an RSV-coded hospitalization or by a laboratory-confirmed RSV-positive test identified in MiBa, which must have been recorded within 28 days prior to or 48 hours after the RSV-related event (date of discharge or date of RSV-positive test). Assessed from index date + 14 days until end of follow-up. | Prescription of prednisolone (ATC codes: H02AB06) or inpatient hospital contact where the ICD-10 code J44  (including sublevels) has been registered as the primary or  secondary diagnosis, preceded by an RSV-coded hospitalization or by a laboratory-confirmed RSV-positive test identified in MiBa (i.e., recorded within 28 days prior to or 48 hours after the RSV-related event). |
| Asthma exacerbation | Time to first inpatient or outpatient hospital contact (date of admission) registered as the primary or secondary diagnosis. Assessed from index date + 14 days until end of follow-up. | Inpatient or outpatient hospital contact where at least one of the following ICD-10 codes (including sublevels) have been registered as the primary or secondary diagnosis: J45, J46. |

**Abbreviations:** ATC, Anatomical Therapeutic Chemical; COPD, chronic obstructive pulmonary disease; ICD-10, International Classification of Diseases, Tenth Revision; MACE, major adverse cardiovascular event; MiBa, Danish Microbiology Database; RSV, respiratory syncytial virus.

### **Supplemental Table S2**. Estimated Effectiveness of Adjuvanted RSVPreF3 Vaccine Against Clinical Outcomes Among Individuals Aged ≥60 Years Living with COPD, Stratified by Season.

|  |  | **VE in 2024/25 season** | | **VE in 2025/26 season** | |
| --- | --- | --- | --- | --- | --- |
|  |  | **Vaccinated** | **Matched unvaccinated** | **Vaccinated** | **Matched unvaccinated** |
| **RSV-related severe COPD exacerbations** | Events, n | 0 | 42 | 1‒4 | 22 |
|  | Follow-up, PY | 3,582 | 13,137 | - | 7,219 |
|  | IR (95% CI), events per 1,000 PY | 0  (0; 84) | 320  (230; 432) | - | 305  (191; 462) |
|  | VE (95% CI), % | 100.0%  (73.8; 100.0) | (ref) | 33.3‒83.3%  (-52.7‒20.9; 77.2‒99.1) | (ref) |
| **RSV-related asthma exacerbations** | Events, n | 0 | 7 | NA | NA |
|  | Follow-up, PY | 3,582 | 13,144 | NA | NA |
|  | IR (95% CI), events per 1,000 PY | 0  (0; 84) | 53  (21; 110) | NA | NA |
|  | VE (95% CI), % | 100.0%  (-57.0%; 100.0%) | (ref) | NA | (ref) |
| **RSV-related pneumonia** | Events, n | 1‒4 | 31 | 1‒4 | 21 |
|  | Follow-up, PY | - | 13,139 | - | 7,220 |
|  | IR (95% CI), events per 1,000 PY | - | 236  (160; 335) | - | 291  (180; 445) |
|  | VE (95% CI), % | 52.7‒88.2%  (-8.3‒43.9; 83.8‒99.4) | (ref) | 30.1‒82.5%  (-60.0‒17.1; 76.1‒99.1) | (ref) |
| **RSV-related mortality** | Events, n | 0 | 12 | 0 | 9 |
|  | Follow-up, PY | 3,582 | 13,146 | 1,967 | 7,224 |
|  | IR (95% CI), events per 1,000 PY | 0  (0; 84) | 91  (47; 160) | 0  (0; 152) | 125  (57; 237) |
|  | VE (95% CI), % | 100.0%  (8.4; 100.0) | (ref) | 100.0%  (-22.3; 100.0) | (ref) |
| **MACE^a^** | Events, n | 70 | 346 | 58 | 221 |
|  | Follow-up, PY | 3,563 | 13,075 | 1,954 | 7,180 |
|  | IR (95% CI), events per 1,000 PY | 1,965  (1,532; 2,482) | 2,646  (2,375; 2,941) | 2,969  (2,255; 3,839) | 3,078  (2,686; 3,512) |
|  | VE (95% CI), % | 24.5%  (2.4; 41.7) | (ref) | 1.6%  (-31.6; 26.4) | (ref) |
| **Cardiovascular mortality** | Events, n | 41 | 233 | 30 | 142 |
|  | Follow-up, PY | 3,582 | 13,146 | 1,967 | 7,224 |
|  | IR (95% CI), events per 1,000 PY | 1,145  (821; 1,553) | 1,772  (1,552; 2,015) | 1,525  (1,030; 2,178) | 1,966  (1,656; 2,317) |
|  | VE (95% CI), % | 36.0%  (10.7; 54.1) | (ref) | 23.3%  (-13.8; 48.4) | (ref) |
| **Respiratory mortality** | Events, n | 131 | 600 | 59 | 383 |
|  | Follow-up, PY | 3,582 | 13,146 | 1,967 | 7,224 |
|  | IR (95% CI), events per 1,000 PY | 3,657  (3,058; 4,340) | 4,564  (4,207; 4,945) | 3,000  (2,285; 3,871) | 5,302  (4,785; 5,861) |
|  | VE (95% CI), % | 21.3%  (4.9; 34.9) | (ref) | 44.0%  (26.3; 57.5) | (ref) |
| **Cardiovascular and respiratory mortality** | Events, n | 160 | 765 | 76 | 475 |
|  | Follow-up, PY | 3,582 | 13,146 | 1,967 | 7,224 |
|  | IR (95% CI), events per 1,000 PY | 4,466  (3,802; 5,215) | 5,819  (5,415; 6,247) | 3,864  (3,046; 4,839) | 6,576  (5,998; 7,195) |
|  | VE (95% CI), % | 24.5%  (10.4; 36.4) | (ref) | 42.0%  (26.1; 54.5) | (ref) |
| **All-cause mortality** | Events, n | 203 | 1,172 | 109 | 732 |
|  | Follow-up, PY | 3,582 | 13,146 | 1,967 | 7,224 |
|  | IR (95% CI), events per 1,000 PY | 5,667  (4,914; 6,503) | 8,915  (8,413; 9,441) | 5,542  (4,552; 6,688) | 10,133  (9,413; 10,896) |
|  | VE (95% CI), % | 37.4%  (27.4; 46.1) | (ref) | 46.1%  (34.0; 55.9) | (ref) |

**Notes:** An event was considered RSV-related when it was preceded (occurring within 28 days prior) or shortly followed (48 hours after) by an RSV-coded hospitalization or by a laboratory-confirmed RSV-positive test identified in MiBa.

^a^MACE included hospitalization for heart failure, myocardial infarction, unstable angina, stroke, or cardiovascular death.

**Abbreviations:** CI, confidence interval; COPD, chronic obstructive pulmonary disease; IR, incidence rate; MACE, major adverse cardiovascular events; MiBa, Danish Microbiology Database; N/n, number; PY, person-years; RSV, respiratory syncytial virus.
